# An ECG-AI–based chest pain pathway for triage, discharge, and early invasive decisions: a counterfactual evaluation in the emergency department

**DOI:** 10.64898/2026.11.30.26369345

**Authors:** Youngjin Cho, Taegyun Kim, Chang-Hwan Yoon, Joonghee Kim, Ki Hong Kim, Jeong Ho Park, Ki Jeong Hong, Woon Yong Kwon

**Affiliations:** Division of Cardiology, Department of Internal Medicine, Seoul National University Bundang Hospital, Seoul National University College of Medicine, Seongnam, Korea; ARPI Inc., Seongnam, Korea; Department of Emergency Medicine, Seoul National University Hospital, Seoul National University College of Medicine, Seoul, Korea; Department of Emergency Medicine, Seoul National University Bundang Hospital, Seoul National University College of Medicine, Seongnam, Korea

**Keywords:** acute coronary syndrome, electrocardiography, artificial intelligence, HEART score, risk stratification

## Abstract

**Study objective:** Emergency department (ED) chest pain care involves three ECG-dependent decisions: at triage, whether the patient has an occlusion myocardial infarction (MI) or is about to deteriorate; after the first troponin, who can be discharged; and who needs early invasive treatment. We evaluated the Buddy Pathway, in which one artificial intelligence (AI) ECG framework supports all three.

**Methods:** Counterfactual application to 10,745 adults in one ED chest pain registry using three AI ECG scores. Comparators were physician and computerized ECG interpretation for the occlusion screen; the Modified Early Warning Score (MEWS) for the deterioration flag; the conventional HEART Pathway for HEART-EB, the HEART score with its ECG component replaced by the AI ACS band (outcome, MI or cardiovascular [CV] death within 30 days); and GRACE for GRACE-EB, GRACE with its ECG term replaced by the AI Critical band (outcome, 6-month mortality).

**Results:** The occlusion screen identified 88.6% of STEMI or STEMI-equivalent cases (90.2% versus 58.0% and 29.1% with physician and computerized interpretation), and the deterioration flag 68.2% of shocks and 82.7% of cardiac arrests within 24 hours (AUC 0.91 and 0.94 versus 0.67 and 0.58 for MEWS). After the initial troponin, 40.9% of patients were low risk, with 30-day MI or CV death of 0.43%, versus 0.85% and 1.28% with the conventional HEART Pathway. GRACE-EB raised the AUC for 6-month mortality from 0.79 to 0.83 (p < 0.001).

**Conclusion:** In this single-center counterfactual analysis, one AI-ECG framework supported all three decisions; prospective evaluation is warranted.

## Introduction

### Background

Chest pain accounts for a large share of ED visits [1], but only a minority of these patients have acute coronary syndrome (ACS). Their care involves three decisions in sequence: (1) at triage, whether the patient has an acutely occluded coronary artery, for which reperfusion delay increases mortality [2], or is about to progress to shock or cardiac arrest; (2) after the first troponin, whether the patient can leave the ED, which matters because crowding and boarding harm all ED patients [3–5]; and (3) among those who stay, whether early invasive treatment is needed, which in non-ST-elevation ACS (NSTE-ACS) rests on prognostic scores [6]. Each decision has a tool, but at each the ECG is read inconsistently or not used at all: (1) occlusion screening relies on ST-segment elevation myocardial infarction (STEMI) criteria, which miss many acute occlusions [7,8], and deterioration is judged from vital signs with the Modified Early Warning Score (MEWS) [9], not from the ECG; (2) the ECG component of the HEART score (History, ECG, Age, Risk factors, Troponin) and the HEART Pathway [10–15] rests on a physician reading with limited reproducibility [16] or on computerized interpretation that is inaccurate for acute ischemia [17,18]; and (3) the GRACE score (Global Registry of Acute Coronary Events) [19–21], the reference prognostic score in NSTE-ACS [6], depends on the same reading and cannot be calculated when it is missing.

### Importance

All three judgments could draw on the same automated ECG analysis framework, applied in the same way to every ECG recorded. ECG Buddy is a commercially available AI-based ECG analysis software that returns scores for STEMI and its equivalents [7,22,23], for ACS, and for a critical event; the three scores have been evaluated in several cohorts [24–31] and externally validated in a multicenter US health system [32].

### Goals of This Investigation

We built a pathway around these three outputs and call it the Buddy Pathway (Figure 1): the STEMI & Equivalents score screens for suspected occlusion MI and the Critical (event) score flags imminent deterioration at triage; the ACS score band replaces the ECG component of the HEART score at the first troponin (HEART-EB); and the Critical (event) band replaces the ECG term of GRACE for patients who are not discharged (GRACE-EB). The pathway adds no step to current care, because all three outputs come from the ECGs already recorded. We applied it counterfactually to a registry cohort and tested one hypothesis per decision: (1) the occlusion screen and the deterioration flag discriminate better than physician or computerized ECG interpretation and MEWS, respectively; (2) the low-risk group of the Buddy Pathway has a 30-day rate of MI or cardiovascular (CV) death below 1% and lower than that of the conventional HEART Pathway; (3) GRACE-EB predicts 6-month mortality better than GRACE.

**Figure 1.**
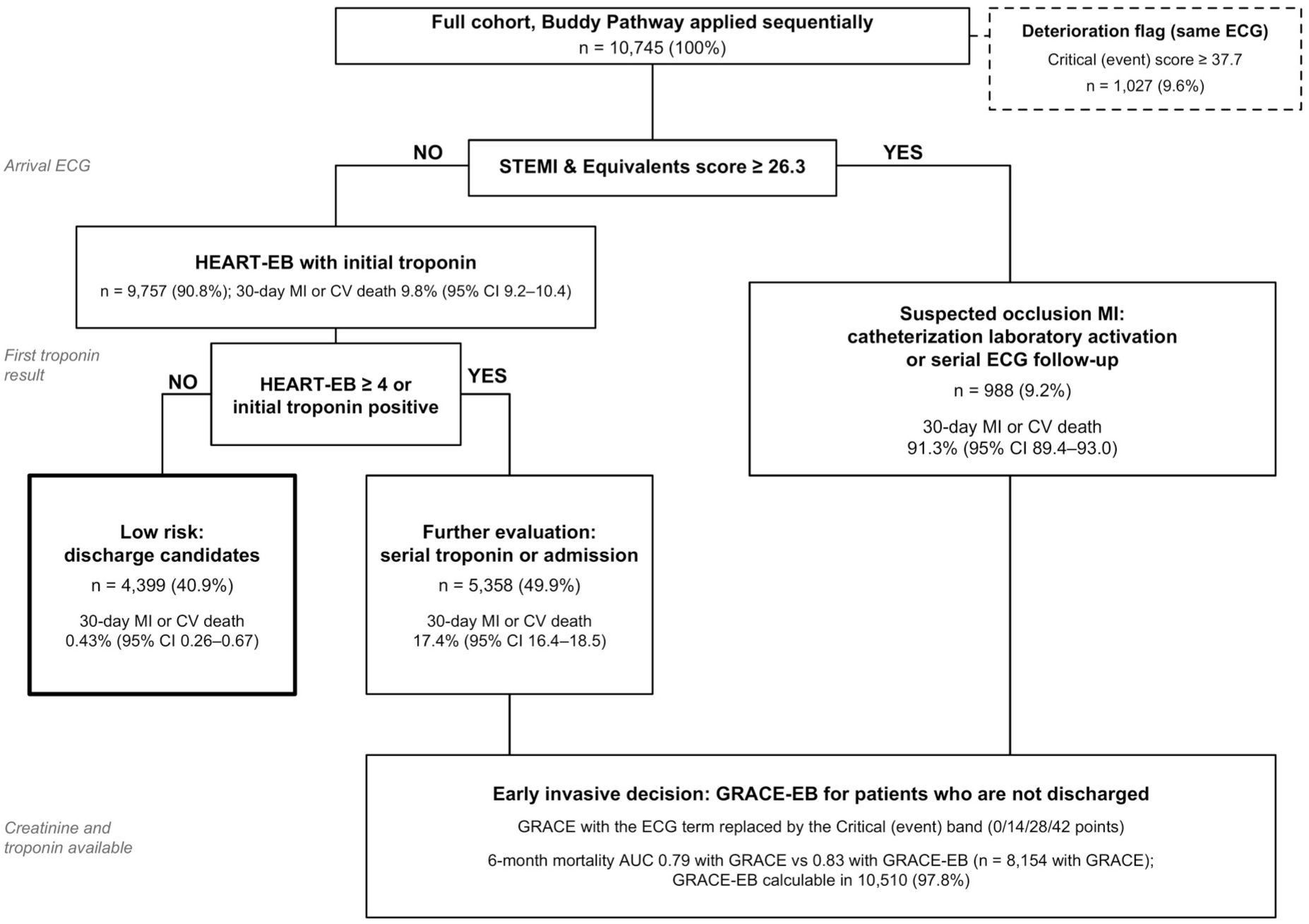
The Buddy Pathway and its application to the full cohort. Each decision box states the rule applied, and each endpoint gives the number of patients and the 30-day rate of MI or CV death; the low-risk endpoint is outlined in bold. The deterioration flag (dashed box) is an alert on the same ECG and does not change the route through the pathway. Percentages are of the full cohort. ECG, electrocardiogram; STEMI, ST-segment elevation myocardial infarction; MI, myocardial infarction; CV, cardiovascular; CI, confidence interval; HEART, History, ECG, Age, Risk factors, Troponin; GRACE, Global Registry of Acute Coronary Events; AUC, area under the curve.

## Materials and Methods

### Study Design and Setting

The underlying model is that the three decisions share one input, the ECG reading, and that replacing it with a consistent automated analysis should improve each decision while the rest of each tool stays unchanged. This was a single-center retrospective study of a prospectively maintained registry; the pathway was applied counterfactually, each patient being assigned to an endpoint by the pathway rules with outcomes taken from the records. Reporting follows STARD 2015 [33] and TRIPOD+AI [34] (checklists in Appendix E1). The institutional review board of Seoul National University Hospital approved the study (approval no. J-2312-122-1494) and waived informed consent. The data source was the ED chest pain registry of the same hospital, in which emergency medicine residents record clinical data and the interpretation of the first ECG; because clinical decisions rest with the attending emergency physician, we call this the emergency physician interpretation.

### Selection of Participants

We analyzed the first registry record of each adult aged 20 years or older between January 2012 and December 2021 who had a 12-lead ECG within 3 hours of arrival. Visits without an initial troponin I within 6 hours were excluded, because the HEART Pathway requires one.

Patients with hypotension at arrival (n = 140) were kept. Each decision was evaluated in the population in which it is made; the comparisons between interpreters used the common cohort, the patients with a documented emergency physician interpretation of the first ECG, because the comparator pathways cannot be scored without it (Appendix E1).

### Index Test and the Buddy Pathway

ECG Buddy (ARPI Inc., Seongnam, Korea) is a commercial AI-based ECG analysis software that returns scores for several clinical conditions on a 0–100 scale, each interpreted through product-defined risk bands, used here as fixed thresholds without recalibration (Table E1) [24,30]. We used three scores: STEMI & Equivalents (acute coronary occlusion), ACS, and Critical (event) (acute deterioration or death), all taken from the arrival ECG. The software ran on the stored waveforms without clinical information or troponin values, and the cohort was not part of its training data.

#### Triage

Occlusion MI is suspected when the STEMI & Equivalents score is in the high-risk band or above (≥ 26.3); the treating physician then activates the catheterization laboratory or, if not convinced, follows serial ECGs. A Critical (event) score in the high-risk band or above (≥ 37.7) flags the patient as at risk of imminent deterioration and prompts early reassessment and escalation; the flag adds an alert and does not change the route of the patient through the pathway.

#### Discharge decision

At the first troponin result, in patients without suspected occlusion MI, we calculated the HEART-EB score (0–11; Table E2): the HEART score with its ECG component replaced by the product risk band of the ACS score (0, 1, 2, or 3 points). A score of 0–3 with a negative initial troponin (≤ 0.04 ng/mL) defines the low-risk group; all other patients remain for further evaluation with serial troponin or admission, the two-way split of the HEART Pathway [10,13].

#### Early invasive decision

For patients who are not discharged, GRACE-EB replaces the ECG term of GRACE (ST deviation, 28 points) with the Critical (event) band, scored in the same way as the ECG component of HEART-EB (Table E2; Appendix E1).

### Comparators

#### Triage

Each comparator pathway had its own occlusion screen at arrival, which we call its STEMI call: ST elevation in the emergency physician interpretation, and an explicit "STEMI" statement in the interpretation printed by the electrocardiograph (a broader computerized definition is reported in Table E3). The comparator for the deterioration flag was MEWS [9].

#### Discharge decision

The conventional HEART Pathway was reconstructed in the same patients in two versions, with the ECG component (0, 1, or 2 points) scored from the emergency physician interpretation of the first ECG or from the interpretation printed by the electrocardiograph (Table E2).

#### Early invasive decision

The comparator for GRACE-EB was GRACE itself [19–21], calculated with the Granger 2003 point-score model [19] from its eight components, with ST deviation taken from the physician interpretation (Appendix E1). Patients without creatinine or a physician ECG interpretation were excluded from this comparison; completion of an unrecorded Killip class and its sensitivity analysis are described in Appendix E1.

### Outcome Measures

#### Triage

The reference standards were STEMI or STEMI-equivalent for the occlusion screen and ACS (STEMI or STEMI-equivalent, non-ST-segment elevation MI, or unstable angina) for the ACS score, derived by the investigators from coronary angiography findings and clinical records of the index hospitalization, blinded to the ECG Buddy outputs and separately from the outcome adjudication. The outcomes for the deterioration flag were shock within 24 hours and cardiac arrest within 24 hours (excluding arrest present at arrival).

#### Discharge decision

The primary safety outcome was MI or CV death within 30 days: MI diagnosed at the index visit (STEMI or NSTEMI) or newly on days 1–30, and death within 30 days with a cardiovascular cause (ICD-10 I00–I99). One emergency medicine researcher, blinded to the AI outputs, adjudicated the outcomes by chart review (Appendix E1), and all analyses used the adjudicated outcomes.

#### Early invasive decision

The outcome was all-cause death within 6 months (180 days), the horizon of the GRACE 6-month model [21]; death within 30 days is also reported.

### Primary Data Analysis

Continuous variables are mean ± standard deviation or median [interquartile range (IQR)], and categorical variables are counts (%), compared with the t test, Wilcoxon test, or chi-square test. Discrimination was summarized as the area under the receiver operating characteristic curve (AUC) with 95% confidence intervals (CIs); AUCs from the same patients were compared with the DeLong test [35]. Sensitivity, specificity, and positive predictive value at the product thresholds are reported descriptively (MEWS thresholds in Appendix E1). Proportions have exact Clopper–Pearson 95% CIs and were compared between pathways with the patient-level paired McNemar test. A hypothesis was considered supported when every comparison it comprised reached two-sided p < 0.05 in the specified direction.

In the registry, the History component was missing in 17.0% of patients and all six risk-factor items in 11.1%; one emergency medicine researcher completed these items from the clinical notes, and an item not documented in the notes was scored 0. Missing ECG interpretations were not imputed. Sensitivity analyses of the low-risk group (Table E4) and results by sex, age, and study period (Table E6) are described in Appendix E1. No sample size calculation was made. Analyses used R 4.4.3 with the pROC package.

## Results

### Characteristics of Study Subjects

After exclusion of 3,155 visits without an initial troponin, 10,745 patients were analyzed (Figure E1). The first ECG was recorded a median of 13 minutes (IQR 8–21) after arrival. Mean age was 62.8 years, and 6,034 (56.2%) were men. STEMI or STEMI-equivalent was present in 832 patients (7.7%), ACS in 2,121 (19.7%), and MI or CV death within 30 days in 1,855 (17.3%) (Table 1). The common cohort comprised 8,323 patients (733 with STEMI or STEMI-equivalent; 30-day event rate 18.5%).

**Table 1.** Baseline characteristics and outcomes of the study population.

| **Variable** | **All (N = 10,745)** | **No 30-day event (n = 8,890)** | **30-day event (n = 1,855)** | **p** |
|---|---|---|---|---|
| Age, years | 62.8 ± 15.3 | 62.1 ± 15.8 | 66.6 ± 12.0 | <0.001 |
| Male sex | 6,034 (56.2%) | 4,662 (52.4%) | 1,372 (74.0%) | <0.001 |
| Diabetes mellitus | 2,556 (28.6%) | 1,968 (26.4%) | 588 (39.5%) | <0.001 |
| Hypertension | 4,982 (52.1%) | 3,949 (49.9%) | 1,033 (62.5%) | <0.001 |
| Dyslipidemia | 2,567 (29.2%) | 2,056 (28.0%) | 511 (35.3%) | <0.001 |
| Current smoking (or quit within 3 months) | 850 (10.6%) | 582 (8.7%) | 268 (20.7%) | <0.001 |
| Family history of premature CAD | 200 (3.0%) | 152 (2.7%) | 48 (4.6%) | 0.002 |
| Obesity (BMI > 30 kg/m<sup>2</sup>) | 138 (1.3%) | 107 (1.2%) | 31 (1.7%) | 0.130 |
| Atherosclerotic disease | 2,163 (20.1%) | 1,665 (18.7%) | 498 (26.8%) | <0.001 |
| Initial troponin I, ng/mL | 0.01 [0.01–0.04] | 0.01 [0.01–0.02] | 0.23 [0.04–1.88] | <0.001 |
| HEART-EB score | 4 [2–6] | 3 [2–5] | 8 [7–9] | <0.001 |
| STEMI or STEMI-equivalent | 832 (7.7%) | 4 (<0.1%)‡ | 828 (44.6%) | <0.001 |
| ACS§ | 2,121 (19.7%) | 472 (5.3%) | 1,649 (88.9%) | <0.001 |
| Shock within 24 hours | 355 (3.3%) | 132 (1.5%) | 223 (12.0%) | <0.001 |
| Cardiac arrest within 24 hours | 75 (0.7%) | 7 (0.1%) | 68 (3.7%) | <0.001 |
| Death within 30 days | 191 (1.8%) | 111 (1.2%) | 80 (4.3%) | <0.001 |
| Death within 6 months | 579 (5.4%) | 453 (5.1%) | 126 (6.8%) | 0.004 |
| Hospital admission | 4,417 (42.8%) | 2,716 (32.0%) | 1,701 (92.3%) | <0.001 |

Mean ± SD, median [IQR], or n (%); p from the t test, Wilcoxon test, or chi-square test. Smoking is of patients with a recorded status (missing in 25.7%); obesity is of all patients, a missing BMI (75.2%) counted as absent. Risk factors and atherosclerotic disease are defined in Table E2. ‡Typical STEMI pattern without MI (vasospastic angina 2, stress cardiomyopathy 1, unstable angina 1). §Includes unstable angina without MI. SD, standard deviation; IQR, interquartile range; BMI, body mass index; CAD, coronary artery disease; STEMI, ST-segment elevation myocardial infarction; ACS, acute coronary syndrome; MI, myocardial infarction.

### Main Results

#### Triage: occlusion screen and deterioration flag

At arrival, the screen identified 88.6% of the 832 patients with STEMI or STEMI-equivalent (Table 2), and 988 patients (9.2%) had suspected occlusion MI. In the common cohort, the STEMI call detected 90.2% of cases with the Buddy Pathway, 58.0% with physician interpretation, and 29.1% with computerized interpretation, at similar specificity. The AUC of the STEMI & Equivalents score was 0.987 (95% CI 0.984–0.990), versus 0.774 for the physician and 0.642 for the computerized STEMI call (both p < 0.001) (Table 2, Figure 2A).

**Figure 2.**
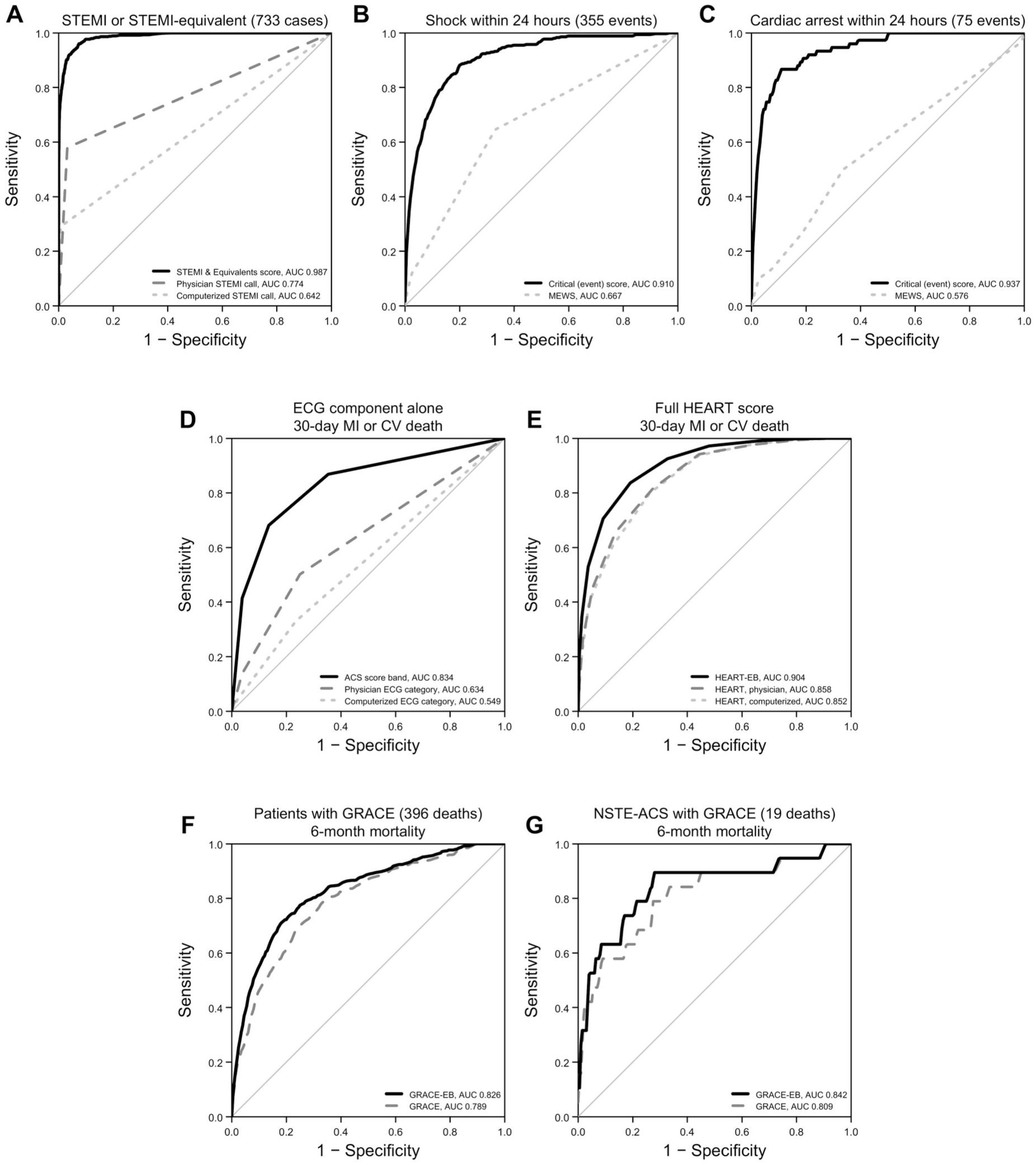
Receiver operating characteristic curves for the three decisions. Triage: (A) STEMI or STEMI-equivalent, STEMI & Equivalents score versus the physician and computerized STEMI calls (common cohort); (B) shock and (C) cardiac arrest within 24 hours, Critical (event) score versus MEWS (full cohort). Discharge decision, MI or CV death within 30 days in the common cohort without STEMI or STEMI-equivalent: (D) ECG component alone, ACS score band versus the physician and computerized ECG categories; (E) full HEART score, HEART-EB versus HEART. Early invasive decision, 6-month mortality, GRACE-EB versus GRACE: (F) patients with GRACE; (G) NSTE-ACS patients with GRACE. Numbers of cases, events, or deaths in parentheses; AUCs with confidence intervals and p values in Tables 2–4. MEWS, Modified Early Warning Score; NSTE-ACS, non-ST-elevation acute coronary syndrome; GRACE, Global Registry of Acute Coronary Events; AUC, area under the curve.

**Table 2.** Triage: the occlusion screen and the deterioration flag compared with conventional ECG interpretation and MEWS

| **Target condition** | **Test (threshold)** | **Cohort** | **Events / N** | **Sensitivity, %** | **Specificity, %** | **PPV, %** | **AUC (95% CI)** | **p vs ECG Buddy score** |
|---|---|---|---|---|---|---|---|---|
| STEMI or STEMI-equivalent | STEMI & Equivalents (≥ 26.3) | Full | 832 / 10,745 | 88.6 | 97.5 | 74.6 | 0.987 (0.984–0.990) | — |
|  | STEMI & Equivalents (≥ 26.3) | Common | 733 / 8,323 | 90.2 | 97.1 | 74.9 | 0.987 (0.984–0.990) | — |
|  | Physician STEMI call | Common | 733 / 8,323 | 58.0 | 96.8 | 63.8 | 0.774 (0.756–0.792) | <0.001 |
|  | Computerized STEMI call | Common | 733 / 8,323 | 29.1 | 99.3 | 79.2 | 0.642 (0.625–0.658) | <0.001 |
| Shock within 24 h | Critical (event) (≥ 37.7) | Full | 355 / 10,745 | 68.2 | 92.4 | 23.6 | 0.910 (0.895–0.925) | — |
|  | MEWS (≥ 4) | Full | 206 / 9,522 | 19.4 | 92.9 | 5.7 | 0.667 (0.631–0.704) | <0.001 |
|  | MEWS (≥ 5) | Full | 206 / 9,522 | 12.1 | 97.4 | 9.4 |  |  |
| Cardiac arrest within 24 h | Critical (event) (≥ 37.7) | Full | 75 / 10,745 | 82.7 | 91.0 | 6.0 | 0.937 (0.913–0.962) | — |
|  | MEWS (≥ 4) | Full | 30 / 9,522 | 13.3 | 92.6 | 0.6 | 0.576 (0.475–0.677) | <0.001 |
|  | MEWS (≥ 5) | Full | 30 / 9,522 | 10.0 | 97.2 | 1.1 |  |  |

Full cohort, N = 10,745; common cohort, patients with a physician ECG interpretation, N = 8,323. Comparisons with MEWS are paired within the 9,522 patients with complete vital signs. PPV, positive predictive value; MEWS, Modified Early Warning Score; AUC, area under the receiver operating characteristic curve; CI, confidence interval.

**Table 3.** Discharge decision: the Buddy Pathway compared with the conventional HEART Pathway with physician or computerized ECG interpretation (common cohort)

| **Measure** | **Buddy Pathway** | **HEART Pathway, physician** | **HEART Pathway, computerized** | **p, Buddy vs physician** | **p, Buddy vs computerized** |
|---|---|---|---|---|---|
| ECG component AUC (95% CI) | 0.834 (0.819–0.850) | 0.634 (0.615–0.652) | 0.549 (0.532–0.567) | <0.001 | <0.001 |
| HEART score AUC (95% CI) | 0.904 (0.894–0.915) | 0.858 (0.845–0.870) | 0.852 (0.839–0.864) | <0.001 | <0.001 |
| Suspected occlusion MI, N (%) | 882 (10.6%) | 666 (8.0%) | 269 (3.2%) |  |  |
| Events, n (%) | 806 (91.4%) | 482 (72.4%) | 223 (82.9%) |  |  |
| Further evaluation, N (%) | 4,030 (48.4%) | 4,008 (48.2%) | 4,383 (52.7%) |  |  |
| Events, n (%) | 721 (17.9%) | 1,029 (25.7%) | 1,272 (29.0%) |  |  |
| Low risk, N (%) | 3,411 (41.0%) | 3,649 (43.8%) | 3,671 (44.1%) |  |  |
| Events, n (%) | 15 (0.44%) | 31 (0.85%) | 47 (1.28%) | 0.001 | <0.001 |
| Events, positive second troponin excluded, n (%) | 9 (0.27%) | 15 (0.42%) | 24 (0.66%) | 0.149 | 0.002 |
| STEMI or STEMI-equivalent in the low-risk group, n | 0 | 5 | 18 | 0.074 | <0.001 |

Common cohort, N = 8,323. Event, MI or CV death within 30 days. Each pathway applies its own STEMI call (Table 2) and its own ECG scoring (Table E2). AUCs are for the 30-day event in patients without STEMI or STEMI-equivalent (N = 7,511). p, paired tests in the same patients (DeLong for AUC, McNemar otherwise). Event percentages are of the endpoint group; after exclusion of a positive second troponin, of the remaining low-risk patients. MI, myocardial infarction; CV, cardiovascular; AUC, area under the receiver operating characteristic curve; CI, confidence interval.

**Table 4.** Early invasive decision: GRACE-EB versus GRACE for 6-month and 30-day mortality

| **Outcome** | **Cohort** | **N** | **Deaths, n** | **GRACE AUC (95% CI)** | **GRACE-EB AUC (95% CI)** | **p** |
|---|---|---|---|---|---|---|
| 6-month mortality | Patients with GRACE | 8,154 | 396 | 0.789 (0.766–0.812) | 0.826 (0.805–0.848) | <0.001 |
|  | NSTE-ACS patients with GRACE | 1,015 | 19 | 0.809 (0.693–0.925) | 0.842 (0.730–0.954) | 0.067 |
|  | Registry Killip class only (unrecorded scored as class I) | 8,154 | 396 | 0.788 (0.765–0.811) | 0.826 (0.804–0.848) | <0.001 |
|  | GRACE-EB calculable | 10,510 | 561 | — | 0.817 (0.799–0.835) | — |
| 30-day mortality | Patients with GRACE | 8,154 | 125 | 0.840 (0.806–0.873) | 0.873 (0.843–0.904) | <0.001 |
|  | NSTE-ACS patients with GRACE | 1,015 | 5 | 0.831 (0.553–1.000) | 0.837 (0.560–1.000) | 0.238 |
|  | GRACE-EB calculable | 10,510 | 184 | — | 0.850 (0.823–0.876) | — |

GRACE, the Granger 2003 point score; mortality, all-cause death within 180 or 30 days of arrival. GRACE-EB, GRACE with the ECG term replaced by the Critical (event) band (Table E2). Patients with GRACE, those with creatinine and a physician ECG interpretation, an unrecorded Killip class completed from the ED record (Appendix E1 (Methods E1)); registry Killip class only, the same patients with an unrecorded class scored as I; GRACE-EB calculable, all patients with the non-ECG components. p, GRACE-EB vs GRACE (DeLong). NSTE-ACS, ACS excluding STEMI or STEMI-equivalent; GRACE, Global Registry of Acute Coronary Events; AUC, area under the receiver operating characteristic curve; CI, confidence interval.

On the same ECG, 1,027 patients (9.6%) carried the Critical (event) flag. The flag identified 242 of 355 patients (68.2%) who developed shock within 24 hours and 62 of 75 (82.7%) who had cardiac arrest within 24 hours; at matched specificity, MEWS identified 19.4% and 13.3% (Table 2). The AUC of the Critical (event) score was 0.91 (95% CI 0.89–0.93) for shock and 0.94 (95% CI 0.91–0.96) for cardiac arrest, versus 0.67 and 0.58 for MEWS (both p < 0.001) (Figure 2B–C). Hypothesis 1 was supported.

Among the 9,757 patients without suspected occlusion MI, 584 (6.0%) carried the flag (Table E5). Their rate of shock was 15.4% versus 0.9% in unflagged patients, and their rate of cardiac arrest 2.4% versus 0.09%; the flag identified 90 of 171 shocks and 14 of 22 cardiac arrests in this group.

#### Discharge decision

At the first troponin result, HEART-EB divided the 9,757 patients without suspected occlusion MI into further evaluation (49.9% of the cohort; 30-day MI or CV death 17.4%) and low risk (40.9%; 0.43%, 95% CI 0.26–0.67%) (Figure 1). Within the further-evaluation group, the event rate rose from 5.8% (score 0–3 with positive troponin) to 7.9% (score 4–6) and 46.0% (score 7 or higher). The 19 events in the low-risk group were 15 MIs and 4 CV deaths; none was a STEMI or STEMI-equivalent.

A second troponin was measured in 40.1% of the low-risk group. After removal of patients with a documented positive second result, 4,340 patients (40.4%) remained, with 11 events (0.25%; 95% CI 0.13–0.45%). Event rates stayed below 1% under alternative low-risk definitions (Table E4) and across sex, age, and period subgroups (Table E6).

In the common cohort without STEMI or STEMI-equivalent, the ECG component alone predicted MI or CV death within 30 days with an AUC of 0.834 (95% CI 0.819–0.850) when scored from the ACS score band, versus 0.634 with physician and 0.549 with computerized ECG categories; the full HEART scores gave 0.904, 0.858, and 0.852 (all p < 0.001) (Table 3, Figure 2D–E).

In the common cohort, the three pathways classified similar proportions as low risk (41.0%, 43.8%, and 44.1%), with 30-day MI or CV death of 0.44%, 0.85%, and 1.28% (Buddy vs physician p = 0.001; vs computerized p < 0.001) (Table 3); after removal of patients with a positive second troponin, 0.27%, 0.42%, and 0.66%. Hypothesis 2 was supported. The further-evaluation group was of similar size under the three pathways, but its event rate was 17.9% with the Buddy Pathway compared with 25.7% and 29.0%. No STEMI or STEMI-equivalent case reached the low-risk group with the Buddy Pathway, compared with 5 with physician and 18 with computerized interpretation.

The Buddy Pathway and the conventional pathways assigned the same endpoint to 85.1% (physician) and 83.7% (computerized) of patients (Table E7). Where they disagreed, the Buddy Pathway mostly kept for further evaluation patients whom the conventional pathway would have discharged (436 and 439 patients; 30-day event rates 2.8% and 3.0%), whereas the reverse reclassification carried 1 and 3 events. The low-risk advantage persisted when all STEMI or STEMI-equivalent cases were removed before scoring (0.41% vs 0.71% and 0.77%; Table E4).

Within these endpoints, the triage flag identified about half of the shocks that followed, including 18 of the 33 shocks and both cardiac arrests among the 181 flagged low-risk patients (Table E5).

#### Early invasive decision

GRACE could be calculated in the 8,154 patients (75.9%) who had creatinine and a physician ECG interpretation; 396 of them died within 6 months. In these patients, GRACE-EB raised the AUC from 0.79 to 0.83 (95% CI 0.80–0.85; p < 0.001) (Table 4, Figure 2F), which supported hypothesis 3. In NSTE-ACS (1,015 patients, 19 deaths), the AUCs were 0.81 and 0.84 (p = 0.067) (Figure 2G). GRACE-EB, which does not need the physician interpretation, was calculable in 10,510 patients (97.8% of the cohort), with an AUC of 0.82 (95% CI 0.80–0.84).

## Limitations

This was a retrospective, counterfactual analysis at one tertiary ED with a high event rate. Positive predictive values would be lower in EDs with fewer occlusions and events, whereas the sensitivities and AUCs on which the hypotheses rest do not depend on prevalence; the effect of the pathway on actual disposition and time to reperfusion was not observed.

Outcomes were adjudicated from in-hospital records, so events diagnosed elsewhere were missed; these would raise the absolute low-risk event rates of all three pathways alike without altering their comparison. The physician interpretation was missing in 22.5% of patients, and the common cohort used for the interpreter comparisons had a higher event rate (18.5% vs 17.3%); the full-cohort low-risk rate of 0.43% does not depend on this restriction. Sensitivity analyses point the same way: the low-risk rate stayed below 1% with all STEMI or STEMI-equivalent cases removed before scoring and with missing HEART items scored 0 (Table E4), and GRACE-EB kept its advantage with the registry Killip class alone (Table 4). Only the arrival ECG and a single conventional troponin were used, so performance with serial ECGs and high-sensitivity troponin remains to be tested, and the NSTE-ACS GRACE comparison had few deaths.

## Discussion

In 10,745 ED patients with chest pain, none of whom had contributed to model development, a single AI-ECG framework applied to the arrival ECG served the three decisions of chest pain care. At triage, it identified 89% of STEMI or STEMI-equivalent cases before blood sampling and most of the patients who developed shock or cardiac arrest within 24 hours, far better than MEWS. At the first troponin, it classified 41% of patients as low risk with a 30-day event rate of 0.43%, about half that of the conventional HEART Pathway. For the patients who stayed, GRACE-EB predicted 6-month mortality better than GRACE.

For occlusion screening, computerized interpretation detected only 29% of STEMI or STEMI-equivalent cases and physician-read ST elevation 58%, consistent with the occlusion MI literature [7,8,22,23] and the limits of rule-based automated interpretation [17,18]. The Buddy Pathway detected 90% without a rise in false alarms, with an AUC in line with recent ECG AI models for coronary occlusion [36,37]. What this study adds is the downstream consequence of a weak screen: STEMI-equivalents that pass it proceed to HEART scoring, and some reach the low-risk group. One in four suspected occlusions did not meet the reference standard, a cost of additional ECGs and reassessment that favors a sensitive threshold.

Imminent deterioration has no tool in the conventional pathway beyond vital signs, which may still be normal when the ECG already shows what is about to happen. Most relevant to ED operations are the patients without suspected occlusion MI, who otherwise wait for troponin and HEART scoring: 6.0% of them carried the flag, with a rate of shock more than ten times that of unflagged patients. Among flagged patients later classified as low risk for ACS, 18 developed shock and 2 had cardiac arrest within 24 hours, from conditions that an ACS pathway by design does not capture; the flag shows which of these patients need evaluation for non-ACS causes first.

For the discharge decision, the gain came from the ECG: with the other HEART components held constant, replacing the ECG component raised the AUC from 0.858 to 0.904, and the advantage persisted when all STEMI or STEMI-equivalent cases were removed before scoring, so it is not explained by the occlusion screen alone. The low-risk proportion was similar to that of the conventional HEART Pathway, but the further-evaluation group had an event rate of 17.9% rather than 25.7–29.0%, because the more sensitive screen had moved much of the event burden to the suspected-occlusion-MI endpoint. Where the pathways disagreed, the patients the Buddy Pathway kept had event rates above the level accepted for discharge, and the reverse reclassification carried almost no events. Within the further-evaluation group, the HEART-EB score can guide the intensity of evaluation: a score of 7 or higher carried a 30-day event rate of 46.0%.

Our low-risk event rate of 0.43% lies within the range reported for the HEART Pathway with serial troponin [10,13] and below the 1–2% MACE of a low-risk HEART score alone [38,39]. We used a single conventional troponin I measurement, whereas current guidelines [1,6] recommend rapid high-sensitivity algorithms [40]. Because the ECG output does not use troponin, its added value should carry over to these algorithms, and a multisite high-sensitivity HEART Pathway report [41] supports testing the combination.

For the early invasive decision, a GRACE score above 140 is one of the high-risk features for which the 2023 ESC and the 2025 ACC/AHA guidelines consider early angiography reasonable [6,42]. GRACE requires an ECG interpretation [19–21], the component most often missing here, so that GRACE could be calculated in 75.9% of patients. Replacing its ECG term with the Critical (event) band raised the AUC for 6-month mortality from 0.79 to 0.83 and extended the score to 97.8% of the cohort; the 140-point threshold should be validated for GRACE-EB in NSTE-ACS cohorts.

In summary, three outputs of a single AI-ECG framework served the three decisions of ED chest pain care: the occlusion screen and the deterioration flag at triage, before any laboratory result; HEART-EB at the first troponin, with about half the low-risk events of the conventional HEART Pathway; and GRACE-EB for the patients who stay, without waiting for a physician ECG interpretation. Because the pathway uses only ECGs already recorded, it can run alongside existing care; a prospective multicenter comparison with the conventional HEART Pathway is the next step.

## Declarations

### Author contributions

YC, JK, KJH, and WYK conceived and designed the study. YC, TK, JK, KHK, and JHP collected and curated the data. YC, TK, and JK analyzed the data. TK and JK performed the chart review. JK developed the software. KHK and JHP provided resources. YC and JK prepared the figures. YC, TK, and JK drafted the manuscript, and all authors contributed substantially to its revision. KJH and WYK supervised the study. JK takes responsibility for the paper as a whole. YC and TK contributed equally as first authors; KJH and WYK contributed equally as corresponding authors.

### Data sharing statement

The patient-level data will not be made available, because sharing is not permitted under institutional regulations and the terms of the ethics approval; a data dictionary will therefore not be provided. ECG Buddy is a commercial product, and its model is not available.

Aggregate results are reported in the tables and in Appendix E1. The analysis code (R) will be available from the date of article publication upon request to the corresponding author, Woon Yong Kwon, MD, PhD.

### Ethics approval

Approved by the institutional review board of Seoul National University Hospital (approval no. J-2312-122-1494); informed consent was waived because of the retrospective design.

### Reporting guidelines

The STARD 2015 and TRIPOD+AI checklists are provided in Appendix E1 (Tables E8 and E9).

### Use of artificial intelligence in writing

A large language model was used to assist with language editing and formatting of the manuscript text under the authors’ direction. The authors reviewed and edited all content and take full responsibility for it. No generative AI was used to create, analyze, or interpret data.

## Data Availability

The patient-level data cannot be shared under institutional regulations and the terms of the ethics approval. ECG Buddy is a commercial product, and its model is not available. Aggregate results are reported in the tables and in Appendix E1. The analysis code (R) is available from the corresponding author on reasonable request.

## References

1. Gulati M, Levy PD, Mukherjee D, et al. 2021 AHA/ACC/ASE/CHEST/SAEM/SCCT/SCMR guideline for the evaluation and diagnosis of chest pain: a report of the American College of Cardiology/American Heart Association Joint Committee on Clinical Practice Guidelines. Circulation. 2021;144(22):e368–e454.

2. Terkelsen CJ, Sørensen JT, Maeng M, et al. System delay and mortality among patients with STEMI treated with primary percutaneous coronary intervention. JAMA. 2010;304(7):763–771.

3. Bernstein SL, Aronsky D, Duseja R, et al. The effect of emergency department crowding on clinically oriented outcomes. Acad Emerg Med. 2009;16(1):1–10.

4. Singer AJ, Thode HC Jr, Viccellio P, et al. The association between length of emergency department boarding and mortality. Acad Emerg Med. 2011;18(12):1324–1329.

5. Pines JM, Pollack CV Jr, Diercks DB, et al. The association between emergency department crowding and adverse cardiovascular outcomes in patients with chest pain. Acad Emerg Med. 2009;16(7):617–625.

6. Byrne RA, Rossello X, Coughlan JJ, et al. 2023 ESC Guidelines for the management of acute coronary syndromes. Eur Heart J. 2023;44(38):3720–3826.

7. Meyers HP, Bracey A, Lee D, et al. Accuracy of OMI ECG findings versus STEMI criteria for diagnosis of acute coronary occlusion myocardial infarction. Int J Cardiol Heart Vasc. 2021;33:100767.

8. Khan AR, Golwala H, Tripathi A, et al. Impact of total occlusion of culprit artery in acute non-ST elevation myocardial infarction: a systematic review and meta-analysis. Eur Heart J. 2017;38(41):3082–3089.

9. Subbe CP, Kruger M, Rutherford P, et al. Validation of a modified Early Warning Score in medical admissions. QJM. 2001;94(10):521–526.

10. Mahler SA, Riley RF, Hiestand BC, et al. The HEART Pathway randomized trial: identifying emergency department patients with acute chest pain for early discharge. Circ Cardiovasc Qual Outcomes. 2015;8(2):195–203.

11. Six AJ, Backus BE, Kelder JC. Chest pain in the emergency room: value of the HEART score. Neth Heart J. 2008;16(6):191–196.

12. Backus BE, Six AJ, Kelder JC, et al. A prospective validation of the HEART score for chest pain patients at the emergency department. Int J Cardiol. 2013;168(3):2153–2158.

13. Mahler SA, Lenoir KM, Wells BJ, et al. Safely identifying emergency department patients with acute chest pain for early discharge: the HEART Pathway accelerated diagnostic protocol. Circulation. 2018;138(22):2456–2468.

14. Six AJ, Cullen L, Backus BE, et al. The HEART score for the assessment of patients with chest pain in the emergency department: a multinational validation study. Crit Pathw Cardiol. 2013;12(3):121–126.

15. Poldervaart JM, Reitsma JB, Backus BE, et al. Effect of using the HEART score in patients with chest pain in the emergency department: a stepped-wedge, cluster randomized trial. Ann Intern Med. 2017;166(10):689–697.

16. McCabe JM, Armstrong EJ, Ku I, et al. Physician accuracy in interpreting potential ST- segment elevation myocardial infarction electrocardiograms. J Am Heart Assoc. 2013;2(5):e000268.

17. Schläpfer J, Wellens HJ. Computer-interpreted electrocardiograms: benefits and limitations. J Am Coll Cardiol. 2017;70(9):1183–1192.

18. Garvey JL, Zegre-Hemsey J, Gregg R, et al. Electrocardiographic diagnosis of ST segment elevation myocardial infarction: an evaluation of three automated interpretation algorithms. J Electrocardiol. 2016;49(5):728–732.

19. Granger CB, Goldberg RJ, Dabbous O, et al. Predictors of hospital mortality in the Global Registry of Acute Coronary Events. Arch Intern Med. 2003;163(19):2345–2353.

20. Eagle KA, Lim MJ, Dabbous OH, et al. A validated prediction model for all forms of acute coronary syndrome: estimating the risk of 6-month postdischarge death in an international registry. JAMA. 2004;291(22):2727–2733.

21. Fox KA, Dabbous OH, Goldberg RJ, et al. Prediction of risk of death and myocardial infarction in the six months after presentation with acute coronary syndrome: prospective multinational observational study (GRACE). BMJ. 2006;333(7578):1091.

22. Meyers HP, Bracey A, Lee D, et al. Comparison of the ST-elevation myocardial infarction (STEMI) vs. NSTEMI and occlusion MI (OMI) vs. NOMI paradigms of acute MI. J Emerg Med. 2021;60(3):273–284.

23. Thygesen K, Alpert JS, Jaffe AS, et al. Fourth universal definition of myocardial infarction (2018). Eur Heart J. 2019;40(3):237–269.

24. Kim D, Hwang JE, Cho Y, et al. A retrospective clinical evaluation of an artificial intelligence screening method for early detection of STEMI in the emergency department. J Korean Med Sci. 2022;37(10):e81.

25. Choi YJ, Park MJ, Ko Y, et al. Artificial intelligence versus physicians on interpretation of printed ECG images: diagnostic performance of ST-elevation myocardial infarction on electrocardiography. Int J Cardiol. 2022;363:6–10.

26. Lee SH, Hong WP, Kim J, et al. Smartphone AI vs. medical experts: a comparative study in prehospital STEMI diagnosis. Yonsei Med J. 2024;65(3):174–180.

27. Park MJ, Choi YJ, Shim M, et al. Performance of ECG-derived digital biomarker for screening coronary occlusion in resuscitated out-of-hospital cardiac arrest patients: a comparative study between artificial intelligence and a group of experts. J Clin Med. 2024;13(5):1354.

28. Choi J, Kim J, Spaccarotella C, et al. Smartwatch ECG and artificial intelligence in detecting acute coronary syndrome compared to traditional 12-lead ECG. Int J Cardiol Heart Vasc. 2024;56:101573.

29. Park J, Kim J, Ahn S, et al. AI-ECG supported decision-making for coronary angiography in acute chest pain: the QCG-AID study. J Korean Med Sci. 2025;40(12):e105.

30. Cho Y, Yoon M, Kim J, et al. Artificial intelligence-based electrocardiographic biomarker for outcome prediction in patients with acute heart failure: prospective cohort study. J Med Internet Res. 2024;26:e52139.

31. Choi HM, Kim Y, Kim J, et al. Artificial intelligence-enhanced ECG score for perioperative risk assessment in non-cardiac surgery. Eur Heart J Digit Health. 2026;7(2):ztag006. doi:10.1093/ehjdh/ztag006.

32. Lee H, Kim Y, Sykora D, et al. External validation of ECG artificial intelligence for emergency and cardiac assessment across a large-scale U.S. healthcare system. NPJ Digit Med. 2026;9(1):509. doi:10.1038/s41746-026-02682-7.

33. Bossuyt PM, Reitsma JB, Bruns DE, et al. STARD 2015: an updated list of essential items for reporting diagnostic accuracy studies. BMJ. 2015;351:h5527.

34. Collins GS, Moons KGM, Dhiman P, et al. TRIPOD+AI statement: updated guidance for reporting clinical prediction models that use regression or machine learning methods. BMJ. 2024;385:e078378.

35. DeLong ER, DeLong DM, Clarke-Pearson DL. Comparing the areas under two or more correlated receiver operating characteristic curves: a nonparametric approach. Biometrics. 1988;44(3):837–845.

36. Al-Zaiti SS, Martin-Gill C, Zègre-Hemsey JK, et al. Machine learning for ECG diagnosis and risk stratification of occlusion myocardial infarction. Nat Med. 2023;29(7):1804–1813.

37. Herman R, Meyers HP, Smith SW, et al. International evaluation of an artificial intelligence-powered electrocardiogram model detecting acute coronary occlusion myocardial infarction. Eur Heart J Digit Health. 2024;5(2):123–133.

38. Laureano-Phillips J, Robinson RD, Aryal S, et al. HEART score risk stratification of low- risk chest pain patients in the emergency department: a systematic review and meta-analysis. Ann Emerg Med. 2019;74(2):187–203.

39. Van Den Berg P, Body R. The HEART score for early rule out of acute coronary syndromes in the emergency department: a systematic review and meta-analysis. Eur Heart J Acute Cardiovasc Care. 2018;7(2):111–119.

40. Reichlin T, Schindler C, Drexler B, et al. One-hour rule-out and rule-in of acute myocardial infarction using high-sensitivity cardiac troponin T. Arch Intern Med. 2012;172(16):1211–1218.

41. Veasey CJ, Snavely AC, Kearns ZL, et al. The high-sensitivity HEART Pathway safely reduces hospitalizations regardless of sex or race in a multisite prospective US cohort. Clin Cardiol. 2024;47(10):e70027.

42. Rao SV, O’Donoghue ML, Ruel M, et al. 2025 ACC/AHA/ACEP/NAEMSP/SCAI guideline for the management of patients with acute coronary syndromes: a report of the American College of Cardiology/American Heart Association Joint Committee on Clinical Practice Guidelines. J Am Coll Cardiol. 2025;85(22):2135-2237.

