## Supplementary for "An ECG-AI–based chest pain pathway for triage, discharge, and early invasive decisions: a counterfactual evaluation in the emergency department"

#### Supplementary Tables

##### Supplementary Table 1. The three ECG Buddy outputs: definitions and operating rules in the Buddy Pathway (A), and observed rates of the target condition by risk band in the full cohort (B)

(A) Definitions and operating rules

| ECG Buddy output | Target condition | Risk-band boundaries (score, 0–100) | Use in the Buddy Pathway |
| --- | --- | --- | --- |
| STEMI & Equivalents score | Acute coronary occlusion (STEMI and STEMI-equivalent, occlusion MI) | 8 / 26.3 / 50 | ≥ 26.3 (band 2 or higher): suspected occlusion MI |
| ACS score | ACS (STEMI or STEMI-equivalent plus NSTEMI/unstable angina) | 10 / 21.2 / 41.7 | Band 0–3 = ECG component of HEART-EB (0–3 points) |
| Critical (event) score | Critical clinical event (acute deterioration or death) | 14.5 / 37.7 / 62 | ≥ 37.7 (band 2 or higher): deterioration flag; band 0–3 = ECG term of GRACE-EB (0/14/28/42 points) |

(B) Observed rates by risk band (full cohort)

| Score | Band (score range) | N (%) | Target 1, % | Target 2, % |
| --- | --- | --- | --- | --- |
| STEMI & Equivalents | 0 (<8) | 9,157 (85.2%) | 0.4 | – |
| | 1 (8–26.3) | 603 (5.6%) | 10.4 | – |
| | 2 (26.3–50) | 266 (2.5%) | 37.6 | – |
| | 3 (≥50) | 719 (6.7%) | 88.5 | – |
| ACS | 0 (<10) | 6,020 (56.0%) | 3.9 | 2.5 |
| | 1 (10–21.2) | 2,101 (19.6%) | 15.1 | 11.0 |
| | 2 (21.2–41.7) | 1,127 (10.5%) | 34.4 | 27.1 |
| | 3 (≥41.7) | 1,497 (13.9%) | 78.8 | 78.1 |
| Critical (event) | 0 (<14.5) | 7,679 (71.5%) | 0.4 | 0.1 |
| | 1 (14.5–37.7) | 2,046 (19.0%) | 4.0 | 0.4 |
| | 2 (37.7–62) | 756 (7.0%) | 16.3 | 3.0 |
| | 3 (≥62) | 264 (2.5%) | 45.1 | 14.8 |

Scores are on the 0–100 scale displayed by the product. (A) The three values are the boundaries between bands 0 and 1, 1 and 2, and 2 and 3; band 2 or higher is the high-risk band used by the pathway rules. (B) Percentages in the N column are of the full cohort. Targets 1 and 2: STEMI & Equivalents score, STEMI or STEMI-equivalent (single target, –); ACS score, ACS and MI or CV death within 30 days; Critical (event) score, shock and cardiac arrest within 24 hours. STEMI, ST-segment elevation myocardial infarction; MI, myocardial infarction; ACS, acute coronary syndrome; NSTEMI, non-ST-segment elevation MI; CV, cardiovascular.

#### Supplementary Table 2. Composition of the HEART-EB score (A) and of GRACE and GRACE-EB (B)

(A) HEART-EB (0–11 points)

| HEART-EB component | Points |
| --- | --- |
| History (typicality) | Highly suspicious 2 / moderately suspicious 1 / slightly or non-suspicious 0 |
| Age | ≥ 65 years 2 / 45–64 years 1 / < 45 years 0 |
| Risk factors | ≥ 3 risk factors or history of atherosclerotic disease 2 / 1–2 risk factors 1 / none 0 |
| Troponin (initial) | TnI > 0.12 ng/mL 2 / > 0.04 ng/mL 1 / ≤ 0.04 ng/mL 0 |
| ECG (ECG Buddy ACS score) | ACS score ≥ 41.7 3 / 21.2–41.7 2 / 10–21.2 1 / < 10 0 |

(B) GRACE and GRACE-EB

| Component | Points |
| --- | --- |
| Age, years | < 30: 0 / 30–39: 8 / 40–49: 25 / 50–59: 41 / 60–69: 58 / 70–79: 75 / 80–89: 91 / ≥ 90: 100 |
| Heart rate, /min | < 50: 0 / 50–69: 3 / 70–89: 9 / 90–109: 15 / 110–149: 24 / 150–199: 38 / ≥ 200: 46 |
| Systolic blood pressure, mmHg | < 80: 58 / 80–99: 53 / 100–119: 43 / 120–139: 34 / 140–159: 24 / 160–199: 10 / ≥ 200: 0 |
| Creatinine, mg/dL | < 0.4: 1 / 0.4–0.79: 4 / 0.8–1.19: 7 / 1.2–1.59: 10 / 1.6–1.99: 13 / 2.0–3.99: 21 / ≥ 4.0: 28 |
| Killip class | I: 0 / II: 20 / III: 39 / IV: 59 |
| Cardiac arrest at admission | Yes: 39 / no: 0 |
| Elevated cardiac enzymes (initial troponin I > 0.04 ng/mL) | Yes: 14 / no: 0 |
| ECG term, GRACE | ST-segment deviation in the emergency physician interpretation: 28 / none: 0 |
| ECG term, GRACE-EB | Critical (event) score risk band 0 (< 14.5): 0 / band 1 (14.5–37.7): 14 / band 2 (37.7–62): 28 / band 3 (≥ 62): 42 |

(A) History, Age, Risk factors, and Troponin follow the original HEART score. Risk factors: diabetes, hypertension, dyslipidemia, current or recent (within 3 months) smoking, family history of premature coronary artery disease, and obesity (body mass index > 30). Atherosclerotic disease: prior MI, percutaneous coronary intervention or coronary artery bypass grafting, stroke or transient ischemic attack, or peripheral arterial disease. Troponin thresholds are 1 and 3 times the assay upper reference limit (0.04 ng/mL). The ECG component is the product risk band of the ACS score (Supplementary Table 1). In the conventional HEART Pathway the ECG component was scored from the emergency physician interpretation (normal 0; left bundle branch block [LBBB], T-wave inversion, or nonspecific ST change 1; ST elevation or depression 2) or from the computerized interpretation (nonspecific repolarization abnormality, i.e. LBBB, left ventricular hypertrophy, digoxin effect, paced rhythm, nonspecific ST-T change, or T-wave inversion, 1; ST deviation 2). (B) Points of the GRACE point-score model (Granger 2003); GRACE and GRACE-EB differ only in the ECG term (Methods (GRACE and MEWS calculation)). TnI, troponin I; ACS, acute coronary syndrome.

#### Supplementary Table 3. Cross-tabulation and operating characteristics of the STEMI call against the STEMI or STEMI-equivalent reference standard, by interpreter

| STEMI call, cohort | TP | FP | FN | TN | Sensitivity, % | Specificity, % | PPV, % | NPV, % |
|---|---|---|---|---|---|---|---|---|
| Buddy Pathway, full cohort | 737 | 251 | 95 | 9,662 | 88.6 | 97.5 | 74.6 | 99.0 |
| Buddy Pathway, common cohort | 661 | 221 | 72 | 7,369 | 90.2 | 97.1 | 74.9 | 99.0 |
| Physician, common cohort | 425 | 241 | 308 | 7,349 | 58.0 | 96.8 | 63.8 | 96.0 |
| Computerized (explicit STEMI), common cohort | 213 | 56 | 520 | 7,534 | 29.1 | 99.3 | 79.2 | 93.5 |
| Computerized (broad), common cohort | 336 | 167 | 397 | 7,423 | 45.8 | 97.8 | 66.8 | 94.9 |

STEMI call: Buddy Pathway, STEMI & Equivalents score $\geq 26.3$; physician, ST elevation in the emergency physician interpretation; computerized, explicit "STEMI" statement in the printed interpretation; computerized (broad), additionally any acute MI alert (ACUTE MI, PROBABLY ACUTE MI) or "ST elevation, consider injury or acute infarct". Full cohort N = 10,745 (832 with STEMI or STEMI-equivalent); common cohort N = 8,323 (733). TP, true positive; FP, false positive; FN, false negative; TN, true negative; PPV, positive predictive value; NPV, negative predictive value.

#### Supplementary Table 4. Sensitivity analyses of the low-risk group definition

| Analysis | Cohort | Low risk, N (%) | Event rate, % (95% CI) |
|---|---|---|---|
| Primary analysis | Full, N = 10,745 | 4,399 (40.9%) | 0.43 (0.26–0.67) |
| Positive second troponin excluded | Full, N = 10,745 | 4,340 (40.4%) | 0.25 (0.13–0.45) |
| A: STEMI or STEMI-equivalent removed before scoring | STEMI excluded, N = 9,827 | 4,383 (40.8%) | 0.41 (0.24–0.65) |
| Positive second troponin excluded | STEMI excluded, N = 9,827 | 4,325 (40.3%) | 0.23 (0.11–0.42) |
| B: missing HEART items scored 0 | Full, N = 10,745 | 4,598 (42.8%) | 0.59 (0.39–0.85) |
| Positive second troponin excluded | Full, N = 10,745 | 4,532 (42.2%) | 0.33 (0.19–0.55) |

Event, MI or CV death within 30 days; low-risk percentages are of the full cohort. Primary analysis, no suspected occlusion MI, HEART-EB 0–3, and negative initial troponin, applied in sequence. A, all reference-standard STEMI or STEMI-equivalent cases removed before scoring. B, missing History and risk-factor items scored 0 instead of completed from the chart.

#### Supplementary Table 5. Early identification of acute deterioration by the Critical (event) score at the arrival ECG

| Patient group | Flag | N | Shock within 24 h, n (%) | Cardiac arrest within 24 h, n (%) |
|---|---|---|---|---|
| Without suspected occlusion MI | Flagged | 584 | 90 (15.4%) | 14 (2.4%) |
| | Unflagged | 9,173 | 81 (0.88%) | 8 (0.09%) |
| Further evaluation | Flagged | 403 | 72 (17.9%) | 12 (3.0%) |
| | Unflagged | 4,955 | 66 (1.3%) | 8 (0.16%) |
| Low risk | Flagged | 181 | 18 (9.9%) | 2 (1.1%) |
| | Unflagged | 4,218 | 15 (0.36%) | 0 (0.00%) |

Flag, Critical (event) score ≥ 37.7 on the arrival ECG; suspected occlusion MI, STEMI & Equivalents score ≥ 26.3. Full cohort N = 10,745; without suspected occlusion MI N = 9,757, divided by HEART-EB into further evaluation and low risk (Methods (The Buddy Pathway)). Percentages are of the N in each row.

##### Supplementary Table 6. Performance of the Buddy Pathway in subgroups

| Subgroup | N | Triage | | | Discharge decision | | |
| --- | --- | --- | --- | --- | --- | --- | --- |
| | | **Occlusion sensitivity, %** | **Occlusion specificity, %** | **AUC for shock (95% CI)** | **HEART-EB AUC (95% CI)** | **Low risk, N (%)** | **Events, n; % (95% CI)** |
| All patients | 10,745 | 88.6 | 97.5 | 0.910 (0.895–0.925) | 0.896 (0.887–0.906) | 4,399 (40.9%) | 19; 0.43 (0.26–0.67) |
| Men | 6,034 | 88.5 | 96.4 | 0.909 (0.890–0.927) | 0.886 (0.874–0.898) | 2,038 (33.8%) | 11; 0.54 (0.27–0.96) |
| Women | 4,711 | 88.8 | 98.7 | 0.909 (0.882–0.936) | 0.900 (0.882–0.918) | 2,361 (50.1%) | 8; 0.34 (0.15–0.67) |
| Age < 65 years | 5,206 | 91.1 | 97.7 | 0.932 (0.910–0.954) | 0.916 (0.903–0.929) | 3,119 (59.9%) | 12; 0.38 (0.20–0.67) |
| Age ≥ 65 years | 5,539 | 86.4 | 97.3 | 0.887 (0.865–0.909) | 0.891 (0.878–0.904) | 1,280 (23.1%) | 7; 0.55 (0.22–1.12) |
| 2012–2016 | 5,133 | 86.6 | 97.6 | 0.885 (0.863–0.907) | 0.882 (0.867–0.896) | 1,875 (36.5%) | 14; 0.75 (0.41–1.25) |
| 2017–2021 | 5,612 | 90.7 | 97.4 | 0.930 (0.907–0.953) | 0.910 (0.898–0.923) | 2,524 (45.0%) | 5; 0.20 (0.06–0.46) |

Full cohort. Occlusion sensitivity and specificity, STEMI & Equivalents score ≥ 26.3 against STEMI or STEMI-equivalent; AUC for shock, Critical (event) score; HEART-EB AUC and low-risk events, MI or CV death within 30 days in patients without suspected occlusion MI; low risk, HEART-EB 0–3 with negative initial troponin.

##### Supplementary Table 7. Cross-tabulation of Buddy Pathway endpoints against the conventional HEART Pathway endpoints (common cohort)

(A) Conventional HEART Pathway with physician interpretation

| Buddy Pathway endpoint | Suspected occlusion MI | Further evaluation | Low risk |
| --- | --- | --- | --- |
| Suspected occlusion MI | 455 (440) | 404 (359) | 23 (7) |
| Further evaluation | 160 (40) | 3,434 (669) | 436 (12) |
| Low risk | 51 (2) | 170 (1) | 3,190 (12) |

(B) Conventional HEART Pathway with computerized interpretation

| Buddy Pathway endpoint | Suspected occlusion MI | Further evaluation | Low risk |
| --- | --- | --- | --- |
| Suspected occlusion MI | 219 (214) | 624 (570) | 39 (22) |
| Further evaluation | 37 (9) | 3,554 (699) | 439 (13) |
| Low risk | 13 (0) | 205 (3) | 3,193 (12) |

Common cohort, N = 8,323. Cells are N (events), event being MI or CV death within 30 days; rows, Buddy Pathway endpoint; columns, endpoint under the conventional HEART

Pathway with the stated interpretation. Agreement: 7,079 (85.1%) against the physician pathway, 6,966 (83.7%) against the computerized pathway.

#### Supplementary Table 8. STARD 2015 checklist

| Item | STARD 2015 item | Location |
| --- | --- | --- |
| 1 | Identification as a study of diagnostic accuracy using at least one measure of accuracy | Title; Abstract |
| 2 | Structured abstract | Abstract |
| 3 | Clinical background, including the intended use and clinical role of the index test | Introduction |
| 4 | Study objectives and hypotheses | Introduction (final paragraph); Methods (Study design, hypotheses, and ethics) (hypotheses 1–3) |
| 5 | Whether data collection was planned before (prospective) or after (retrospective) the index test and reference standard were performed | Methods (Study design, hypotheses, and ethics) (retrospective analysis of a prospectively maintained registry) |
| 6 | Eligibility criteria | Methods (Data source and participants) |
| 7 | On what basis potentially eligible participants were identified | Methods (Data source and participants) (registry enrollment); Supplementary Fig. 1 |
| 8 | Where and when potentially eligible participants were identified | Methods (Data source and participants) |
| 9 | Whether participants formed a consecutive, random, or convenience series | Methods (Data source and participants) (all consecutive index visits meeting eligibility) |
| 10a | Index test, in sufficient detail to allow replication | Methods (Index test); Supplementary Table 1 |
| 10b | Reference standard, in sufficient detail to allow replication | Methods (Outcomes and reference standards) |
| 11 | Rationale for choosing the reference standard | Methods (Outcomes and reference standards) |
| 12a | Definition of and rationale for test positivity cut-offs of the index test, distinguishing prespecified from exploratory | Methods (Index test; The Buddy Pathway) (product-fixed thresholds, prespecified); Supplementary Table 1 |
| 12b | Definition of and rationale for test positivity cut-offs of the reference standard | Methods (Outcomes and reference standards) |
| 13a | Whether clinical information and reference standard results were available to the performers or readers of the index test | Methods (Index test) (the model receives the ECG only; no clinical or reference information) |
| 13b | Whether clinical information and index test results were available to the assessors of the reference standard | Methods (Outcomes and reference standards) (reference standards assigned from angiography and clinical records blinded to the AI outputs; outcome adjudicator also blinded) |
| 14 | Methods for estimating or comparing measures of diagnostic accuracy | Methods (Statistical analysis) |
| 15 | How indeterminate index test or reference standard results were handled | Not applicable: all ECGs yielded all three scores; none was excluded for signal quality |
| 16 | How missing data on the index test and reference standard were handled | Methods (Statistical analysis) |
| 17 | Any analyses of variability in diagnostic accuracy, distinguishing prespecified from exploratory | Supplementary Table 6 (subgroups); Supplementary Table 4 (sensitivity analyses) |
| 18 | Intended sample size and how it was determined | Methods (Statistical analysis) (sample size statement) |

| Item | STARD 2015 item | Location |
| --- | --- | --- |
| 19 | Flow of participants, using a diagram | Supplementary Fig. 1 |
| 20 | Baseline demographic and clinical characteristics of participants | Table 1 |
| 21a | Distribution of severity of disease in those with the target condition | Table 1 (STEMI/NSTEMI, troponin, HEART-EB); Supplementary Table 1 |
| 21b | Distribution of alternative diagnoses in those without the target condition | Not available (final non-ACS diagnoses were not systematically recorded); Discussion (deterioration-flag paragraph: ACS scope) |
| 22 | Time interval and any clinical interventions between index test and reference standard | Methods (Outcomes and reference standards) (reference standards based on the index hospitalization) |
| 23 | Cross tabulation of the index test results by the results of the reference standard | Supplementary Table 3 |
| 24 | Estimates of diagnostic accuracy and their precision | Tables 3–4; Supplementary Tables 1, 3–5 |
| 25 | Any adverse events from performing the index test or the reference standard | Not applicable (counterfactual application; no test-related intervention) |
| 26 | Study limitations, including sources of potential bias, statistical uncertainty, and generalizability | Discussion (limitations paragraph) |
| 27 | Implications for practice, including the intended use and clinical role of the index test | Discussion |
| 28 | Registration number and name of registry | Not registered |
| 29 | Where the full study protocol can be accessed | No separate protocol; the analysis plan, including the product-fixed thresholds, is described in the Methods |
| 30 | Sources of funding and other support; role of funders | Funding statement |

#### Supplementary Table 9. TRIPOD+AI checklist

| Item | TRIPOD+AI item | Location |
| --- | --- | --- |
| 1 | Title identifies the study as developing or evaluating a prediction model, target population, and outcome | Title |
| 2 | Structured abstract (TRIPOD+AI for Abstracts) | Abstract |
| 3a | Background and rationale, including the intended use of the model | Introduction |
| 3b | Objectives, including whether the study describes development, evaluation, or both | Introduction (final paragraph): external validation of an existing model and counterfactual pathway evaluation |
| 4a | Sources of data | Methods (Data source and participants) |
| 4b | Dates of data collection and follow-up | Methods (Data source and participants) (January 2012 to December 2021; 30-day and 6-month outcomes) |
| 5a | Study setting | Methods (Data source and participants) |
| 5b | Eligibility criteria | Methods (Data source and participants) |
| 5c | Details of treatments received, if relevant | Not applicable |
| 6 | Data preparation (cleaning, preprocessing, handling of poor-quality data) | Methods (Index test) (stored 12-lead waveforms analyzed as recorded; all ECGs scored); Methods (Statistical analysis) |
| 7a | Outcome definition and time horizon | Methods (Outcomes and reference standards) |

| Item | TRIPOD+AI item | Location |
| --- | --- | --- |
| 7b | Actions to blind outcome assessment | Methods (Outcomes and reference standards) (reference-standard assignment and outcome adjudication blinded to AI outputs) |
| 8a | Predictors: definition and measurement | Methods (Index test; The Buddy Pathway) (ECG scores; HEART components); Supplementary Tables S1–S2 |
| 8b | Actions to blind predictor assessment | Methods (Index test) (automated model; no clinical inputs) |
| 9 | Sample size | Methods (Statistical analysis) (sample size statement) |
| 10 | Missing data | Methods (Statistical analysis) |
| 11 | How fairness was addressed | Supplementary Table 6 (performance by sex, age, and period) |
| 12a | Model development: type of model and building procedure | Not applicable (no model development; product model used as released) |
| 12b | Handling of predictors | Methods (The Buddy Pathway) (product risk bands; HEART components) |
| 12c | Performance measures (discrimination, calibration, decision-analytic) | Methods (Statistical analysis) (AUC, sensitivity, specificity, PPV; band-level observed rates in Supplementary Table 1) |
| 12d | Model updating or recalibration | Not performed (thresholds product-fixed; Methods (Index test)) |
| 12e | Comparison with existing models or approaches | Methods (Comparators); Tables 2–4 |
| 13 | Class imbalance | Not applicable (no model training); outcome prevalence reported in Table 1 |
| 14 | Fairness analyses | Supplementary Table 6 |
| 15 | Model output (presentation to users) | Methods (Index test; The Buddy Pathway); Supplementary Table 1 (scores and risk bands as displayed by the product) |
| 16 | Relationship between development and evaluation data (internal, temporal, external) | Methods (Data source and participants) (cohort not used for model development; external evaluation) |
| 17 | Ethical approval and consent | Methods (Study design, hypotheses, and ethics) |
| 18a | Funding | Funding statement |
| 18b | Conflicts of interest | Conflicts of interest statement |
| 18c | Protocol | No separate protocol; analysis plan described in the Methods |
| 18d | Registration | Not registered |
| 18e | Data sharing | Data and code availability statement |
| 18f | Code sharing | Data and code availability statement |
| 19 | Patient and public involvement | None |
| 20a | Participant flow | Supplementary Fig. 1 |
| 20b | Participant characteristics | Table 1 |
| 20c | Comparison of development and evaluation data | Not applicable (development data not part of this study; independence stated in Methods (Data source and participants)) |
| 21 | Model development results (number of participants and events) | Not applicable |
| 22 | Model specification (full model, or availability) | Methods (Index test) (proprietary model; thresholds and outputs specified in Supplementary Table 1) |

| Item | TRIPOD+AI item | Location |
| --- | --- | --- |
| 23a | Model performance with confidence intervals | Tables 3–4; Supplementary Tables 1, 3–5 |
| 23b | Performance in subgroups or fairness assessment | Supplementary Table 6 |
| 24 | Results of model updating | Not applicable |
| 25 | Interpretation in context of prior work | Discussion |
| 26 | Limitations | Discussion (limitations paragraph) |
| 27a | Usability: how and when the model is intended to be used | Introduction (final paragraph); Fig. 1 |
| 27b | Human–AI interaction and user expertise required | Methods (The Buddy Pathway); Discussion (screen and flag prompt reassessment; clinician decides) |
| 27c | Availability of the model and next steps | Methods (Index test) (commercial product); Discussion (final paragraph) |

### Supplementary Figures

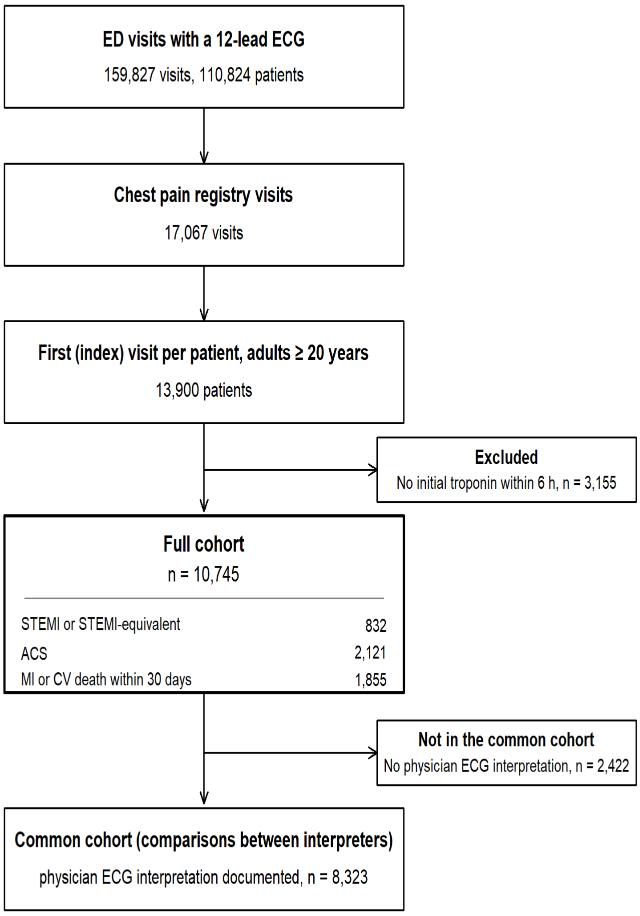


Supplementary Fig. 1. Patient selection. The common cohort, patients with a documented emergency physician interpretation of the first ECG, was used only for the comparisons between interpreters. ED, emergency department; ECG, electrocardiogram; STEMI, ST-segment elevation myocardial infarction; ACS, acute coronary syndrome; MI, myocardial infarction; CV, cardiovascular.
